# Polygenic risk scores reveal missed opportunities in colorectal cancer screening

**DOI:** 10.64898/2026.12.20.26371076

**Authors:** Abishna Parasuraman, Rawaa Eltayib, Graham Radford-Smith, Stuart MacGregor, Mathias Seviiri

**Author notes:** Corresponding author: Mathias Seviiri, Statistical Genetics, Department of Population Health, QIMR Berghofer, 300 Herston Road, Herston, Brisbane, Queensland 4006, Australia.

## Abstract

**Background and aims:** Colorectal cancer (CRC) screening reduces incidence and mortality, but participation is suboptimal and current criteria capture individual risk incompletely. Polygenic risk scores (PRS) could personalise screening, yet screening behaviour among genetically high-risk people is unknown. We assessed screening by genetic risk in three cohorts.

**Methods:** We analysed CARTaGENE (Canada), UK Biobank (UKB) and All of Us (AoU; United States). High genetic risk was the top 20% of an ancestry-adjusted CRC PRS. Screening was assessed against national guidelines in clinically average-risk adults and adults with a first-degree family history. Logistic regression examined ancestry, socioeconomic and care-access factors.

**Results:** Among average-risk adults, 35.9% (1,770/4,934) in CARTaGENE, 22.0% (7,010/31,849) in UKB and 15.9% (26,310/165,439) in AoU had ever been screened. Uptake was lower in non-European ancestries (African vs European: 14.8% vs 26.4% in UKB; 13.3% vs 17.3% in AoU). Screening in high-genetic-risk European-ancestry adults was no higher than in all European-ancestry adults (32.7% vs 36.4% in CARTaGENE, 25.9% vs 26.4% in UKB and 16.5% vs 17.3% in AoU), so 67.3%, 74.1% and 83.5% had never been screened. In high-genetic-risk African and South Asian groups, 11.9%-13.8% had been screened. Family history was associated with higher screening in CARTaGENE (74.2%) and UKB (59.8%), but not AoU (18.6%). Ancestry differences persisted after adjustment in UKB (odds ratios [ORs] 0.57-0.82) but were attenuated in AoU, where a regular care provider was independently associated with screening (OR 1.81, 95% CI 1.47-2.25).

**Conclusions:** Most genetically high-risk adults are currently unscreened. PRS-informed screening will need targeted outreach, particularly for under-served ancestry groups and people without regular care.

**What You Need to Know:** 

**Background:** Current colorectal cancer (CRC) screening strategies rely largely on age and family history and do not account for polygenic risk. Polygenic risk scores (PRS) have been proposed to personalise CRC screening, but screening behaviour among people at elevated genetic risk under existing guidelines is not well characterised.

**Findings:** In three population-based cohorts from Canada, the United Kingdom and the United States, 67% - 84% of European-ancestry adults in the top 20% of the CRC PRS distribution had never been screened, no different from all European-ancestry adults. Screening was lower in non-European ancestry groups (11.9% - 13.8% in genetically high-risk African and South Asian ancestry groups) and in the US cohort; access to a regular care provider was a major determinant of screening.

**Implications for patient care:** Under current screening paradigms, people at substantially elevated genetic risk for CRC are not preferentially screened. PRS-informed screening will need targeted outreach to address disparities related to ancestry and health-care access.

## INTRODUCTION

Colorectal cancer (CRC) is the third most common cancer in men and the second in women, with 1.93 million cases and 900,000 deaths worldwide in 2020^1^. It is also the leading cause of cancer death in people younger than 50 years ^2^. Most CRCs develop from benign adenomatous or serrated polyps, which can take 10 -15 years to become malignant ^3^. Routine and interval screening can therefore prevent CRC by finding and removing polyps early.

Screening reduces CRC incidence and mortality ^4,5^, yet participation remains suboptimal. In the United States, 30–35% of adults aged 45 years and older are not screened as recommended ^6,7^. In Australia, only about 42% of invited adults aged 50 - 74 years took part in the National Bowel Cancer Screening Program in 2022-23 ^8^, and in England about 65% of eligible adults participate^9^. In the United States, the American Cancer Society and the US Preventive Services Task Force lowered the recommended starting age to 45 years ^10–12^, but screening uptake in this younger group remains low ^13^. Current criteria based on family history and red-flag symptoms also capture individual risk incompletely in asymptomatic people ^14,15^.

There is growing interest in adding genome-informed tests to screening guidelines. A polygenic risk score (PRS) aggregates the genetic susceptibility to a disease, here CRC. Because a PRS can be measured once at any age, it could identify genetically high-risk people for tailored screening with existing tests, such as colonoscopy and the immunochemical faecal occult blood test (iFOBT), through earlier, more frequent or delayed screening ^16^. We recently developed a CRC PRS in which people at high genetic risk had a five-fold higher risk of CRC and tended to be diagnosed 15 years earlier than people with moderate genetic risk ^17^.

Many people now classed as average clinical risk (no family history or red-flag symptoms) would be moved to higher-risk categories under PRS-based screening. Like people with a family history, they would be prioritised for earlier screening and shorter surveillance intervals ^18,19^. However, whether they are screened today is unknown.

We therefore assessed uptake of, and adherence to, guideline-recommended CRC screening among genetically high-risk adults with no family history or predisposing condition (such as inflammatory bowel disease [IBD]) in three population-based cohorts from three countries: CARTaGENE (Canada), UK Biobank (United Kingdom) and the All of Us Research Program (United States). We also examined ancestry, socioeconomic and health-care access factors associated with screening and compared screening in people with a first-degree family history. Describing baseline screening in people who would be classed as genetically high risk shows how much outreach PRS-informed screening would need and gives simulation and modelling studies an empirical starting point.

## MATERIALS AND METHODS

### Study populations

We used three population-based cohorts (**Figure 1**; **Table 1**). **CARTaGENE** is a prospective health study in Quebec, Canada, of men and women aged 40-69 years at recruitment (phase A, 2009–2010, n = 19,784; phase B, 2012-2015, n = 23,000; 29,330 had genotype data and a PRS and were available for this analysis)^20^. Age, sex, first language, chronic conditions and cancers, screening behaviour, health outlook and family history were self-reported in surveys. Participants were genotyped on the Illumina global screening array and, after quality control, imputed to the TOPMed panel^21^. To assign genetic ancestry, we computed principal components, projected them onto 1000 Genomes Phase 3 ^22^, and applied a random forest classifier.

**Figure 1.**
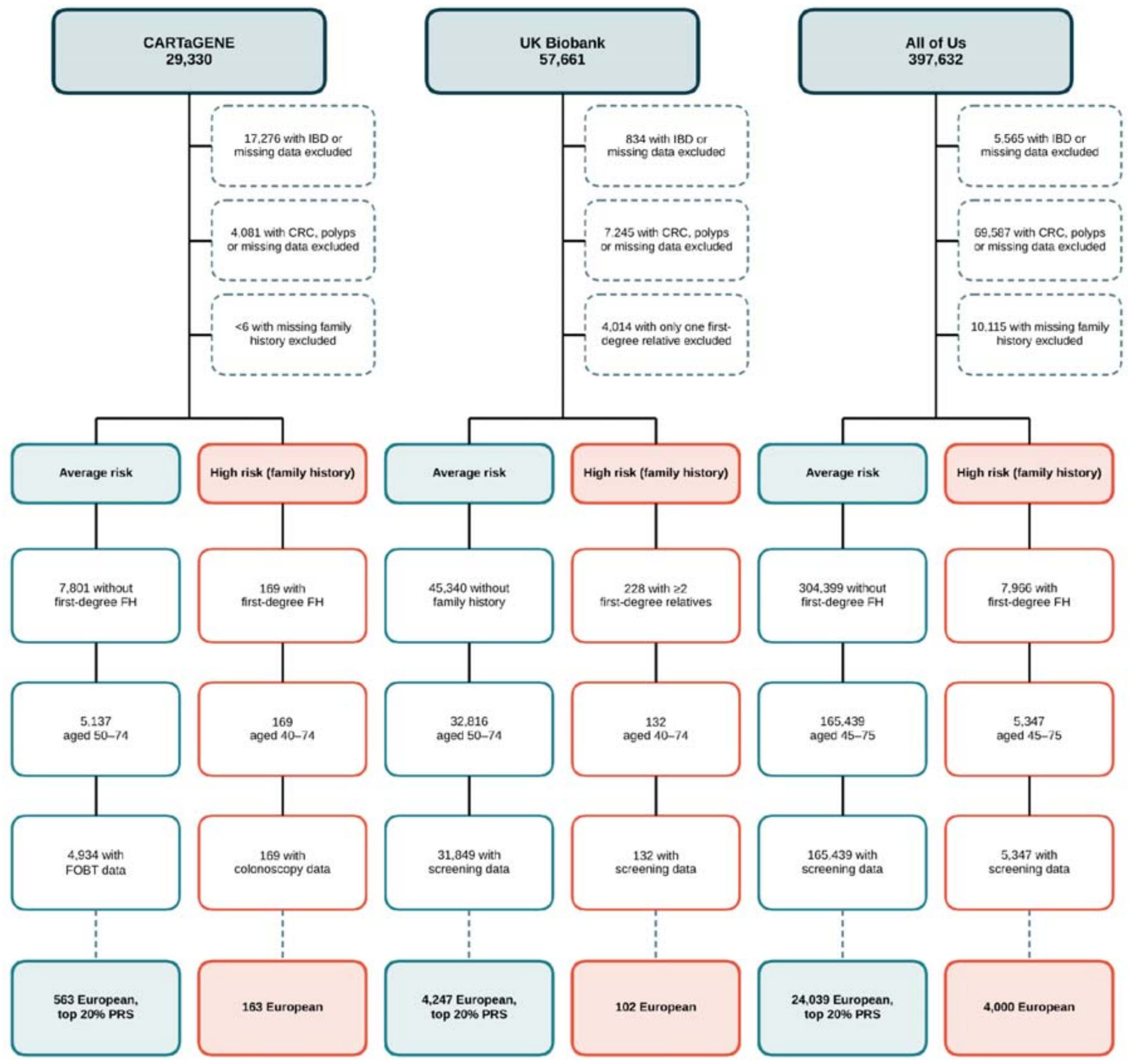
Participant flow. Selection of clinically average-risk and clinically high-risk (first-degree family history) participants in CARTaGENE, UK Biobank and All of Us. People with IBD, past or present CRC, polyps or benign colorectal neoplasms, or missing data were excluded. Screening-eligible ages follow each national guideline. European-ancestry boxes show the groups analysed by genetic risk. FH, family history; FOBT, faecal occult blood test; IBD, inflammatory bowel disease; PRS, polygenic risk score.

**Table 1.** Characteristics of clinically average-risk participants by cohort and genetic ancestry.

| Cohort | Ancestry | Participants, n | Age, years, mean (SD) | Male, n (%) |
|---|---|---|---|---|
| CARTaGENE | European | 4,745 | 59.0 (5.39) | 2,037 (42.9) |
| CARTaGENE | Non-European (combined) | 189 | 57.8 (5.51) | 93 (49.2) |
| UK Biobank | European | 17,807 | 65.5 (5.95) | 8,008 (45.0) |
| UK Biobank | African | 5,524 | 62.9 (5.50) | 2,300 (41.6) |
| UK Biobank | Admixed American | 1,703 | 64.1 (6.02) | 707 (41.5) |
| UK Biobank | East Asian | 1,473 | 63.9 (5.85) | 481 (32.7) |
| UK Biobank | South Asian | 5,342 | 63.8 (6.09) | 2,805 (52.5) |
| All of Us | European | 84,700 | 61.2 (8.78) | 33,294 (39.3) |
| All of Us | African | 42,787 | 59.6 (7.89) | 19,965 (46.7) |
| All of Us | Admixed American | 32,313 | 57.8 (8.28) | 11,569 (35.8) |
| All of Us | East Asian | 3,422 | 58.7 (8.84) | 1,262 (36.9) |
| All of Us | South Asian | 1,720 | 56.8 (8.55) | 838 (48.7) |
| All of Us | Middle Eastern | 497 | 58.4 (8.93) | 230 (46.3) |

SD, standard deviation. CARTaGENE non-European ancestry groups are combined because the individual groups were too small to report.

**United Kingdom Biobank (UKB)** is a prospective cohort of about 500,000 participants in the United Kingdom, with questionnaire, physiological and electronic health record data ^23,24^. Participants were genotyped on the UK BiLEVE Axiom and UK Biobank Axiom arrays and imputed to the Haplotype Reference Consortium panel ^25^. Genetic ancestry was assigned in the same way as in CARTaGENE; we kept participants with at least 75% genetic similarity to a 1000 Genomes super-population. To avoid sample overlap with the PRS discovery data, we analysed a 10% subset of UKB. Screening behaviour in UKB was taken from data fields 2345 and 2355.

**All of Us** is a US research programme, with over 1 million participants and a focus on groups under-represented in biomedical research ^26^. It combines survey, electronic health record (EHR) and biospecimen data, with longitudinal EHR follow-up. The version 8 data release includes over 413,000 participants with whole-genome sequencing ^27^. Genetic ancestry was assigned by the All of Us investigators using the Rye algorithm with 1000 Genomes and the Human Genome Diversity Project as references.

### Ethics

CARTaGENE was approved by the Centre Hospitalier Universitaire Sainte-Justine (ref. MP-21-2011-345, 3297). UK Biobank was approved by the North-West Multi-Centre Research Ethics Committee (ref. 11/NW/0382), with ethical oversight of this analysis by the NHS National Research Ethics Service (ref. 21/NW/0157). The All of Us Institutional Review Board provided ethical oversight. The use of data from all three cohorts in this analysis was approved by the QIMR Berghofer Medical Research Institute Human Research Ethics Committee (P3501). All participants gave informed consent.

### Definition of average and high clinical risk, and CRC screening

In each cohort we defined two clinical risk groups using the local guideline (**Figure 1**). In CARTaGENE, we defined two clinical risk categories to assess uptake and up to date of screening, based on the Quebec screening guidelines^28^(**Figure 1**). For average risk individuals, we restricted our analysis to i) individuals between the ages of 50-74, ii) have no first-degree family history of CRC, iii) no present or history of CRC nor polyps, and iv) no present diagnosis of inflammatory bowel disease. This resulted in a sample size of 4,934 people. We defined screening as self-reported yes to the survey question “Have you ever had a fecal occult blood test or a FOBT?”. To determine screening uptake, we calculated the proportion of individuals who have done an FOBT out of the total eligible participants. We then defined up to date with screening in the average risk population as having answered at least “FOBT done within 2 but less than 3 years ago” to the question “When was the last time you had a FOBT?”. We also excluded individuals who had a colonoscopy following a positive FOBT, as they fall under different follow up guidelines.

For high-risk individuals in CARTaGENE we conducted our analysis in individuals at high risk due to first degree family history. We restricted our analysis to i) individuals aged 40-74, ii) no present or history of CRC nor polyps, and iii) no occurrence of inflammatory bowel disease. This resulted in a total sample size of 169 people. Screening was defined as having answered yes to the question “Have you ever had a sigmoidoscopy or a colonoscopy?”. Up to date with screening could not be analyzed due to colonoscopy records only spanning three years, while the guidelines specify 5-year gaps for high-risk family history individuals.

In the UKB, screening behaviour was assessed using UK Bowel Cancer Screening Program guidelines ^19^ (**Figure 1**). We evaluated two groups: (i) average-risk individuals aged 50 - 74 years with no prior or current history of colorectal cancer, polyps, benign neoplasms of the colon or rectum, inflammatory bowel disease, or any first-degree family history; and (ii) high-risk individuals aged 40-74 years with ≥2 first-degree relatives affected by colorectal cancer, without a personal history of colorectal neoplasia or inflammatory bowel disease. Individuals with these conditions were excluded because they follow specific surveillance guidelines. Screening was defined as having answered yes to the survey question "Have you ever had a screening test for bowel (colorectal) cancer? (Please include tests for blood in the stool/faeces or a colonoscopy or a sigmoidoscopy)". Individuals of average clinical risk were assessed for adherence to screening if they had responded less than two years in survey “Most recent bowel cancer screening”. Whether individuals of high clinical risk were up to date could not be assessed as follow up guidelines is determined by number of family members affected and colonoscopy findings, which was not available information.

In AoU, we extracted screening traits using a range of OMOP codes for FOBT, sigmoidoscopy, CT colonography (CTC), and colonoscopies. We also extracted information regarding diagnosis with CRC, polyps, benign colorectal neoplasms, inflammatory bowel disease, and family history of CRC from EHR and self-reported survey responses. We defined two clinical risk groups for evaluating colorectal cancer screening behaviour based on the US Preventive Services Task Force (USPSTF) guidelines (**Figure 1**). For average-risk individuals, we restricted analyses to; i) individuals aged 45-74 years, ii) without a prior or current diagnosis of colorectal cancer or polyps, iii) without inflammatory bowel disease, and iv) without first-degree family history of colorectal cancer. Screening status was defined using EHR-derived procedure, lab, and condition codes for fecal immunochemical testing, stool DNA testing, sigmoidoscopy, colonoscopy, or CTC. For high-risk individuals, we restricted analyses to; i) individuals aged 40–74 years with at least one first-degree relative with colorectal cancer, ii) without a past or present diagnosis of colorectal cancer or polyps, and iii) without inflammatory bowel disease. Screening was defined using the same EHR-based criteria.

Information on social determinants of health in the All of Us cohort was obtained using self-reported survey results. Specifically, insurance status was captured with the survey item, “Are you covered by health insurance or some other kind of health care plan?” Access to care was assessed using the question, “Is there a place that you usually go to when you are sick or need advice about your health?” Socioeconomic factors were captured through the questions, “What is the highest grade or year of school you completed?” and “What is your annual household income from all sources?”

### Genetic risk

We calculated PRSs in all three cohorts with PLINK2 ^29^, using SNP weights from our recently developed CRC PRS^17^. We applied the same PRS to 1000 Genomes participants and calculated the mean and standard deviation for each super-population (European, African, Admixed American, East Asian and South Asian). Each participant’s raw PRS was converted to an ancestry-adjusted percentile using the cumulative normal probability with the mean and standard deviation of their ancestry group. People in the top 20% (81^st^ - 100^th^ centile) were classed as high genetic risk. Analyses covered clinically average-risk and clinically high-risk participants.

### Statistical analysis

Screening uptake was the proportion of eligible participants with a record of completed screening in each risk group; 95% confidence intervals for proportions used the Wilson method. In UKB, logistic regression compared screening across ancestry groups, with European ancestry as the reference, adjusting for age, sex and the Townsend deprivation index. In All of Us, univariate and multivariable logistic regression tested associations of ancestry, age, sex, education, income, insurance, a regular care provider and English proficiency with screening among participants in the top 20% of the PRS distribution. Annual household income was grouped as low (<$50,000), middle ($50,000–$150,000) or high (>$150,000) using Pew Research Center classifications. Education was grouped as less than high school, high school to university, or university or higher, following international standards. English proficiency was self-reported as "not at all", "not well", "well" or "very well".

## RESULTS

### Study populations

After exclusions (**Figure 1**), the clinically average-risk samples comprised 4,934 participants in CARTaGENE, 31,849 in UKB and 165,439 in All of Us (**Table 1**). CARTaGENE was 96% European ancestry (4,745), UKB 56% (17,807) and All of Us 51% (84,700). Mean age was 59.0 years in European and 57.8 years in non-European participants in CARTaGENE, and ranged from 62.9 to 65.5 across ancestry groups in UKB and 56.8 to 61.2 in All of Us. The clinically high-risk groups, defined by first-degree family history, comprised 169, 132 and 5,347 participants.

### Screening uptake was low in all three cohorts

Among clinically average-risk adults, 35.9% (1,770/4,934) in CARTaGENE, 22.0% (7,010/31,849) in UKB and 15.9% (26,310/165,439) in All of Us had ever been screened (**Figure 2A**). Among participants eligible for the up-to-date assessment, most were adherent: 72.2% (1,419/1,965) in CARTaGENE, 81.2% (254/313) in UKB and 65.7% in All of Us.

**Figure 2.**
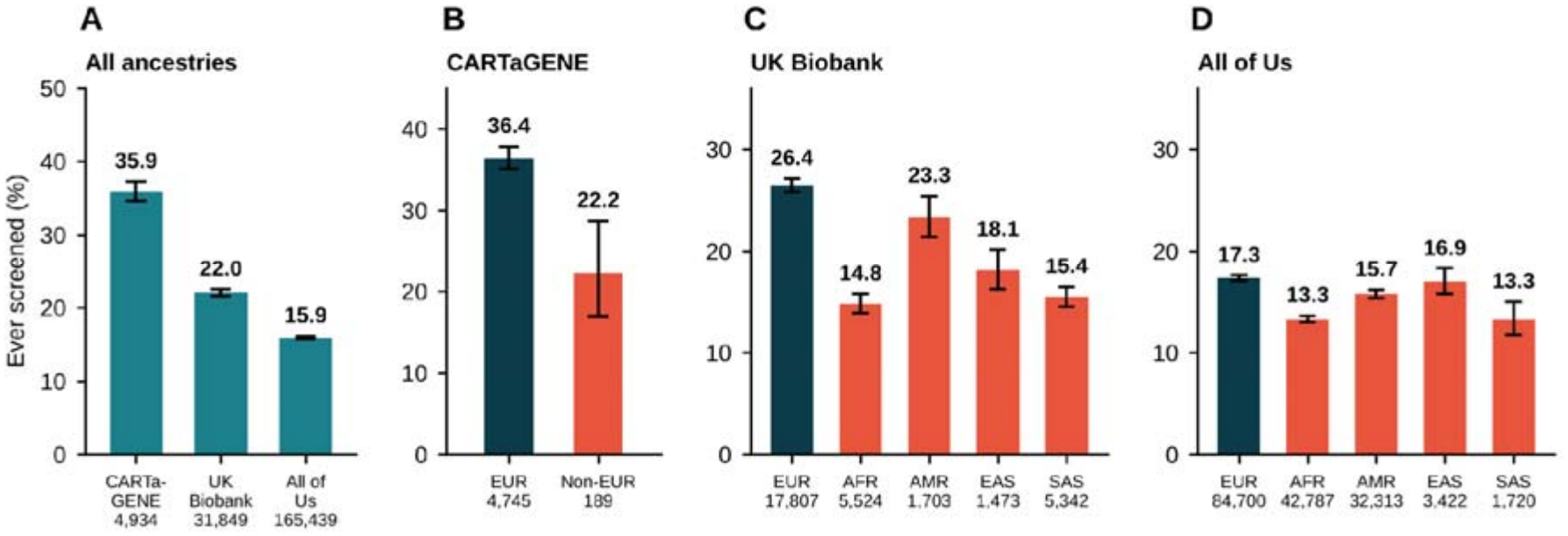
Screening uptake in clinically average-risk adults. (A) Ever screened, by cohort. (B–D) Ever screened by genetic ancestry in CARTaGENE (B), UK Biobank (C) and All of Us (D). Numbers under the bars are participants analysed; whiskers are 95% confidence intervals (Wilson). Non-European ancestry groups in CARTaGENE are combined because the individual groups were too small to report. EUR, European; Non-EUR, non-European; AFR, African; AMR, Admixed American; EAS, East Asian; SAS, South Asian.

Starting screening, rather than keeping up with it, was therefore the main gap.

### Screening was lower in non-European ancestry groups

In the two large cohorts, every non-European ancestry group had a lower screening rate than European ancestry (**Figure 2C and D**). In UKB, 26.4% (4,707/17,807) of European-ancestry participants had been screened, compared with 14.8% (815/5,524) of African, 23.3% (397/1,703) of Admixed American, 18.1% (266/1,473) of East Asian and 15.4% (825/5,342) of South Asian ancestry. In All of Us the corresponding figures were 17.3% (14,658/84,700) for European, 13.3% (5,674/42,787) for African, 15.7% (5,079/32,313) for Admixed American, 16.9% (580/3,422) for East Asian and 13.3% (228/1,720) for South Asian ancestry. In CARTaGENE, screening was 36.4% (1,728/4,745) in European-ancestry participants and 22.2% (42/189) in participants of non-European ancestry, who are combined because the individual groups were too small to report (**Figure 2B**).

### High genetic risk did not change who was screened

Among European-ancestry adults, screening in the top 20% of the PRS distribution was no higher than in all European-ancestry adults (**Figure 3A**): 32.7% (184/563) versus 36.4% in CARTaGENE, 25.9% (1,098/4,247) versus 26.4% in UKB, and 16.5% (3,955/24,039) versus 17.3% in All of Us. Thus 67.3%, 74.1% and 83.5% of genetically high-risk European-ancestry adults had never been screened. The share of European-ancestry participants classed as high genetic risk differed from the nominal 20% (11.9% in CARTaGENE, 23.9% in UKB and 28.4% in All of Us), which may reflect differences between each cohort’s PRS distribution and the 1000 Genomes reference.

**Figure 3.**
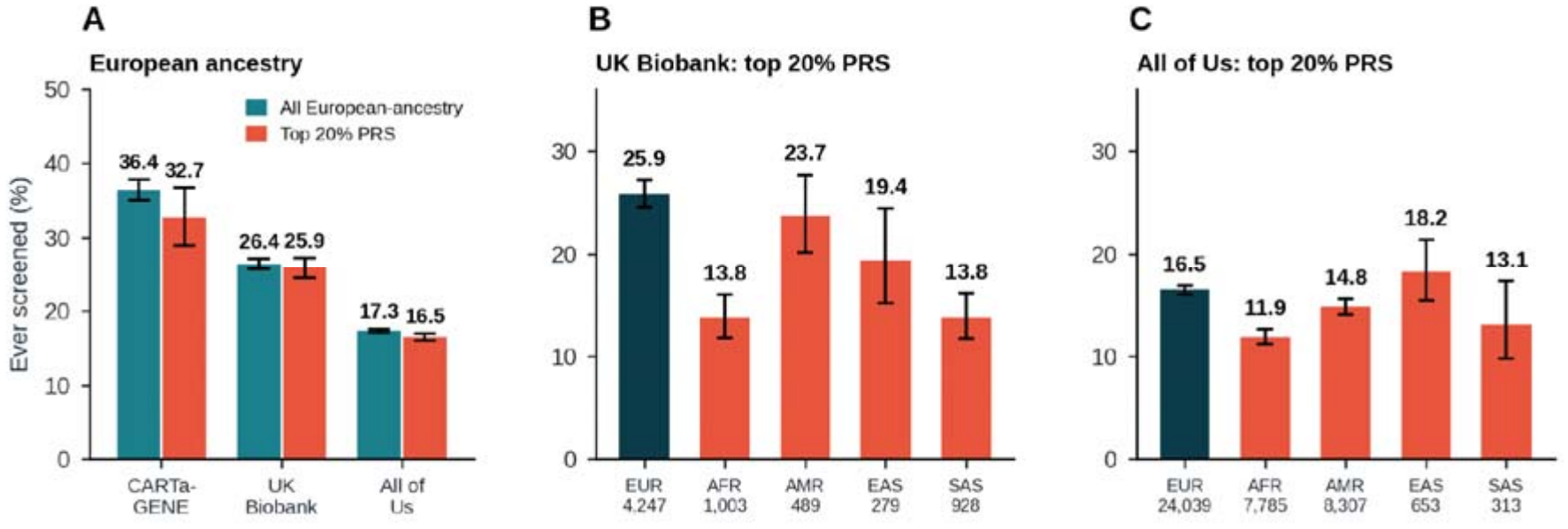
Screening in adults at high genetic risk. (A) European ancestry: ever screened among all participants and among those in the top 20% of the PRS distribution. Of the European-ancestry adults in the top 20%, 67.3% (CARTaGENE), 74.1% (UK Biobank) and 83.5% (All of Us) had never been screened. (B, C) Ever screened among the top 20% of the PRS distribution, by ancestry, in UK Biobank (B) and All of Us (C). Clinically average-risk adults. Numbers under the bars in B and C are participants analysed. Whiskers are 95% confidence intervals (Wilson). CARTaGENE non-European groups were too small to analyse. EUR, European; AFR, African; AMR, Admixed American; EAS, East Asian; SAS, South Asian; PRS, polygenic risk score.

### Screening among genetically high-risk adults was lowest in African and South Asian ancestry

Among genetically high-risk adults, screening was lowest in African and South Asian ancestry groups (**Figure 3B**). In UKB, 13.8% (138/1,003) of African, 23.7% (116/489) of Admixed American, 19.4% (54/279) of East Asian and 13.8% (128/928) of South Asian participants had been screened, compared with 25.9% of European participants. In All of Us, the figures were 11.9% (924/7,785), 14.8% (1,230/8,307), 18.2% (119/653) and 13.1% (41/313), compared with 16.5% of European participants. Sample sizes prevented this analysis in non-European participants in CARTaGENE.

### Family history prompted screening in Canada and the UK, but not in All of Us

Clinically high-risk participants with a first-degree family history were screened more often in CARTaGENE and UKB than average-risk participants, but not in All of Us (**Table 2**). In CARTaGENE, 74.2% (121/163) of European-ancestry participants with an affected first-degree relative had been screened. In UKB, 59.8% (79/132) of participants with two or more affected first-degree relatives had been screened. In All of Us, only 18.6% (993/5,347) had been screened, and 18.2% (726/4,000) among European-ancestry participants. Genetic risk added no further uptake: among European-ancestry participants with a family history who were also at high genetic risk, 75.9% (22/29) in CARTaGENE, 60.0% (18/30) in UKB and 17.5% (229/1,310) in All of Us had been screened.

**Table 2.** Screening among clinically high-risk participants (first-degree family history), overall and among those also at high genetic risk (top 20% of the PRS distribution).

| Cohort and group | Clinically high-risk, n | Screened, n (%) [95% CI] | High genetic risk, n (% of group) | Screened among high genetic risk, n (%) [95% CI] |
|---|---|---|---|---|
| CARTaGENE, European | 163 | 121 (74.2) [67.0-80.3] | 29 (17.8) | 22 (75.9) [57.9-87.8] |
| UK Biobank, all ancestries | 132 | 79 (59.8) [51.3-67.8] | - | - |
| UK Biobank, European | 102 | NR | 30 (29.4) | 18 (60.0) [42.3-75.4] |
| All of Us, all ancestries | 5,347 | 993 (18.6) [17.6-19.6] | - | - |
| All of Us, European | 4,000 | 726 (18.2) [17.0-19.4] | 1,310 (32.8) | 229 (17.5) [15.5-19.6] |

CI, 95% confidence interval (Wilson); NR, not reported. Clinically high-risk was defined as one or more affected first-degree relatives (CARTaGENE, All of Us) or two or more (UK Biobank). Non-European groups in CARTaGENE, UK Biobank and All of Us are not shown because of small numbers; UK Biobank screening in European-ancestry participants with a family history was not reported.

### Ancestry differences were attenuated by socioeconomic and access factors in All of Us

In UKB, unadjusted odds of screening were lower than for European ancestry in African (OR 0.49, 95% CI 0.44-0.56; P = 3.6 × 10 ³ ), Admixed American (OR 0.77, 0.65-0.90; P = 1.8 × 10⁻³), East Asian (OR 0.57, 0.46-0.71; P = 2.9 × 10 ) and South Asian ancestry (OR 0.50, 95% CI 0.46-0.71; P = 8.18 × 10 ³ ). The differences persisted after adjustment for age, sex and deprivation: African OR 0.71 (0.62-0.82; P = 3.2 × 10 ), Admixed American 0.82 (0.67-1.00; P = 0.047), East Asian 0.74 (0.58-0.93; P = 0.013) and South Asian 0.57 (0.50–0.65; P = 1.8 × 10 ¹ ) (**Figure 4A**).

**Figure 4.**
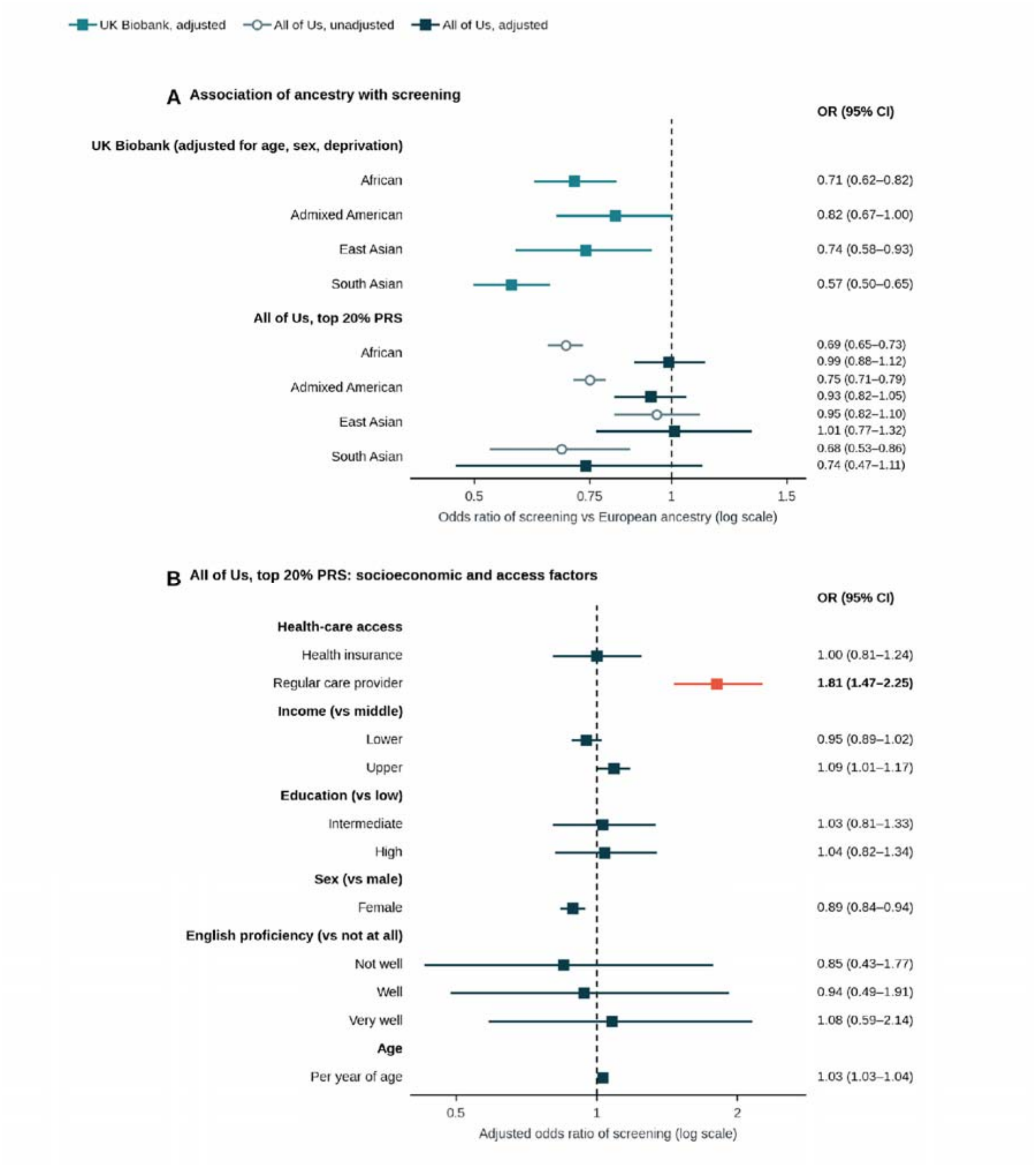
Association of ancestry and other factors with screening. (A) Odds ratios (ORs) of screening for each ancestry group versus European ancestry: UK Biobank adjusted for age, sex and Townsend deprivation index; All of Us (top 20% of the PRS distribution) unadjusted and adjusted. (B) Adjusted ORs for socioeconomic and access factors in All of Us (top 20% of the PRS distribution). Horizontal lines are 95% confidence intervals; the dashed line marks OR = 1. Income categories: low (<$50,000), middle ($50,000–$150,000), high (>$150,000). Education: less than high school, high school to university, university or higher. The adjusted model included age, sex, income, education, insurance, regular care provider and English proficiency.

In All of Us, among genetically high-risk participants (**Figure 4**; **Supplementary Figure 1**), unadjusted odds of screening were lower in African (OR 0.69, 0.65-0.73), Admixed American (0.75, 0.71-0.79) and South Asian ancestry (0.68, 0.53-0.86) but not East Asian ancestry (0.95, 0.82–1.10) compared with European ancestry. Screening was higher with more education (high vs low: OR 1.48, 1.38-1.59), health insurance (2.12, 1.93-2.33), a regular care provider (1.79, 1.55-2.06) and older age (1.04 per year), and lower with lower income (0.78, 0.75-0.82). English proficiency and sex were not associated with screening.

After full adjustment, ancestry differences were attenuated and no longer significant: African OR 0.99 (0.88-1.12), Admixed American 0.93 (0.82–1.05), East Asian 1.01 (0.77-1.32) and South Asian 0.74 (0.47-1.11) (**Figure 4A**). Having a regular care provider remained independently associated with screening (OR 1.81, 95% CI 1.47-2.25; P = 4.8 × 10 ), whereas insurance did not (1.00, 0.81-1.24) (**Figure 4B**). Higher income remained associated with screening (1.09, 1.01-1.17; P = 0.029), lower income did not (0.95, 0.89-1.02), and education was not independently associated (high vs low: 1.04, 0.82-1.34). Older age (1.03 per year, 1.03-1.04) was associated with more screening and female sex with less (0.89, 0.84-0.94; P = 9.2 × 10 ).

## DISCUSSION

In three large population-based cohorts, CRC screening was consistently low among adults eligible under current age- and family-history-based guidelines. Uptake differed between cohorts, reflecting differences in health systems, data capture and population composition, but three patterns held throughout. First, adults with a first-degree relative with CRC were screened more often in CARTaGENE and UKB, though not in All of Us. Second, adults at high genetic risk (top 20% of the PRS distribution) were screened at about the same rate as the general population, despite their elevated risk. Third, among participants assessed for adherence, most were up to date, so the main barrier is starting screening rather than keeping up with it.

Screening was lowest in All of Us, where 84% of average-risk adults were unscreened, compared with 78% in UKB and 64% in CARTaGENE. National surveys suggest that roughly two-thirds of US adults aged 45 years and older are screened as recommended ^30,31^, so the All of Us figure is probably an underestimate. CARTaGENE and UKB rely on self-reported screening, whereas All of Us uses EHR data aggregated across health-care sites, which can miss screening done elsewhere. A study of prostate cancer screening likewise found lower rates in All of Us than in other cohorts ^32^, and self-reported cancer screening shows moderate to high concordance with registries ^33^. All of Us is also not representative of the US population, we did not weight it, and it is enriched for communities under-represented in biomedical research, including people of lower socioeconomic status, who are screened less.

Family history is known to increase uptake of cancer screening, probably through higher perceived risk and clinician encouragement ^34^. We saw this in CARTaGENE and UKB but not in All of Us. The link between family history and screening is complex: attitudes and beliefs among people with an affected relative vary widely ^35^, and the effect of family history on screening differs by race and ethnicity ^36^. The inconsistency in All of Us may therefore reflect differences in how family risk is perceived, communicated or acted on across diverse populations, as well as data capture.

Our results show how many genetically high-risk adults have never been screened. Communicating genetic risk to this group may increase screening, but the effect of risk communication on health behaviour varies ^37–39^. By estimating the share of high-risk adults who would benefit from tailored risk communication, this study indicates the scale of public health effort PRS-based screening would need. Personal and cultural beliefs and systemic barriers will remain challenges.

In unadjusted analyses in both UKB and All of Us, screening was lower in non-European ancestry groups, but the two cohorts diverged after adjustment. In UKB, differences persisted after adjustment for age, sex and deprivation, which raises the possibility of residual confounding by unmeasured factors such as health-care navigation, culturally mediated health-seeking behaviour, discrimination or differences in provider recommendation. In All of Us, ancestry differences were attenuated after adjustment for individual-level socioeconomic factors, which suggests that they largely reflect differences in health-care access and socioeconomic circumstance. A regular care provider was the most robust correlate of screening and remained strongly associated after adjustment, whereas insurance status did not independently predict screening. Continuity of care, rather than insurance coverage alone, may therefore be the more proximal determinant of uptake. This agrees with a systematic review of US studies, in which contact with health-care systems, insurance, race and ethnicity, age and education were the factors most often linked to CRC screening ^40^.

## Strengths and limitations

Each cohort has its own recruitment bias (volunteer bias in UKB, regional sampling in CARTaGENE, enrichment for under-represented groups in All of Us), which limits population-level inference. The outcome was “ever having been screened”, and the analysis is cross-sectional, so we cannot infer causes. We used genetic ancestry for ancestry-specific analyses rather than self-reported ethnicity. Self-reported race and ethnicity capture social and environmental factors such as systemic discrimination. Non-European groups were small in CARTaGENE and in the family-history analyses in UKB. The share of European-ancestry participants classed as high genetic risk departed from 20%, so absolute counts in the top 20% should be read with this in mind. Adjusted models in All of Us had wider confidence intervals than unadjusted models, so the attenuation of ancestry differences should be interpreted with caution.

UK guidelines for people with a family history depend on the number of affected relatives and their age at diagnosis. We lacked age at diagnosis, so our high-risk definition does not fully reflect clinical practice. Because two affected first-degree relatives at any age place a person in the moderate-risk category, we used two or more affected relatives to define risk above the population level. This mimics heightened surveillance, including a GP appointment, specialist referral and more personalised communication. We kept the age limits at 40-74 years, which apply to guideline-defined high-risk people (three or more affected relatives) who also meet our definition.

The study uses three large, diverse cohorts, which allows ancestry-specific comparisons and replication of findings under three national screening guidelines. By quantifying current screening behaviour and the proportion of people who would need targeted intervention under a PRS-stratified approach, it offers actionable information for public health planning.

## Conclusion

We applied a recently developed CRC PRS to estimate how many people with high genetic risk are screened today. Screening among genetically high-risk adults did not differ materially from that in the general population: 67% - 84% of European-ancestry adults at markedly elevated genetic risk had never been screened, and only 12% - 14% of genetically high-risk African and South Asian ancestry adults had been screened. These findings describe current practice. Under a PRS-stratified approach, a substantial share of high-risk people would need targeted outreach, which is made harder by existing barriers to health care related to ancestry, income and a regular care provider. The study therefore quantifies baseline screening behaviour and the size of the population that would need to be engaged under risk-stratified screening.

## Data Availability

The CRC PRS weights will be publicly available in the Polygenic Score Catalog upon publication of the paper https://doi.org/10.64898/2026.08.10.26360074.

## Acknowledgement

This work was conducted using the UK Biobank Resource (application number 25331), and the All of Us Biobank. This research has been conducted using Data/Biosamples from CARTaGENE (https://cartagene.qc.ca/en) (project ID: 488635). We would like to thank the participants and investigators of the CARTaGENE study, All of Us and UKB. We also thank the National Institutes of Health’s All of Us Research Program for making the participant level data available for this study.

## Funding

This work was supported by the Next Generation Cancer Research Fellowship (APP2026791) by Cancer Council Queensland (Australia) awarded to MS. SM is supported by an NHMRC Investigator grant (2034568). CARTaGENE receives financial support from Genome Québec (Ministère de l’Économie, de l’Innovation et de l’Énergie), the Canadian Partnership Against Cancer and Health Canada. The funders had no influence in conducting this study.

## Conflict of interest

MS has received payments from Seonix Bio Pty (Australia) to offer professional services on polygenic risk scores/genetic testing for eye diseases, whilst SM is a Co-founder for Seonix Bio Pty and holds stock. None of these relations influenced this study. The rest of the authors declare no conflict of interest.

## CRediT authorship contributions

- Abishna Parasuraman, BSc(Hons): formal analysis (lead); investigation (equal); project administration (equal); visualisation (equal); writing, original draft (leading); writing, review and editing (equal).
- Rawaa Eltayib, MBBS, MSc: formal analysis (supporting); investigation (supporting); project administration (equal); writing, review and editing (supporting).
- Graham Radford-Smith, MD, PhD: reviewing and editing (equal).
- Stuart MacGregor, PhD: investigation (equal); methodology (equal); resources (lead); supervision (equal); writing, review and editing (equal).
- Mathias Seviiri, MD, MPH, PhD: conceptualisation (lead); data curation (lead); funding acquisition (lead); investigation (lead); methodology (lead); project administration (lead); resources (lead); software (lead); supervision (lead); visualisation (equal); writing, original draft (equal); writing, review and editing (lead).

---

**Supplementary Figure 1.**
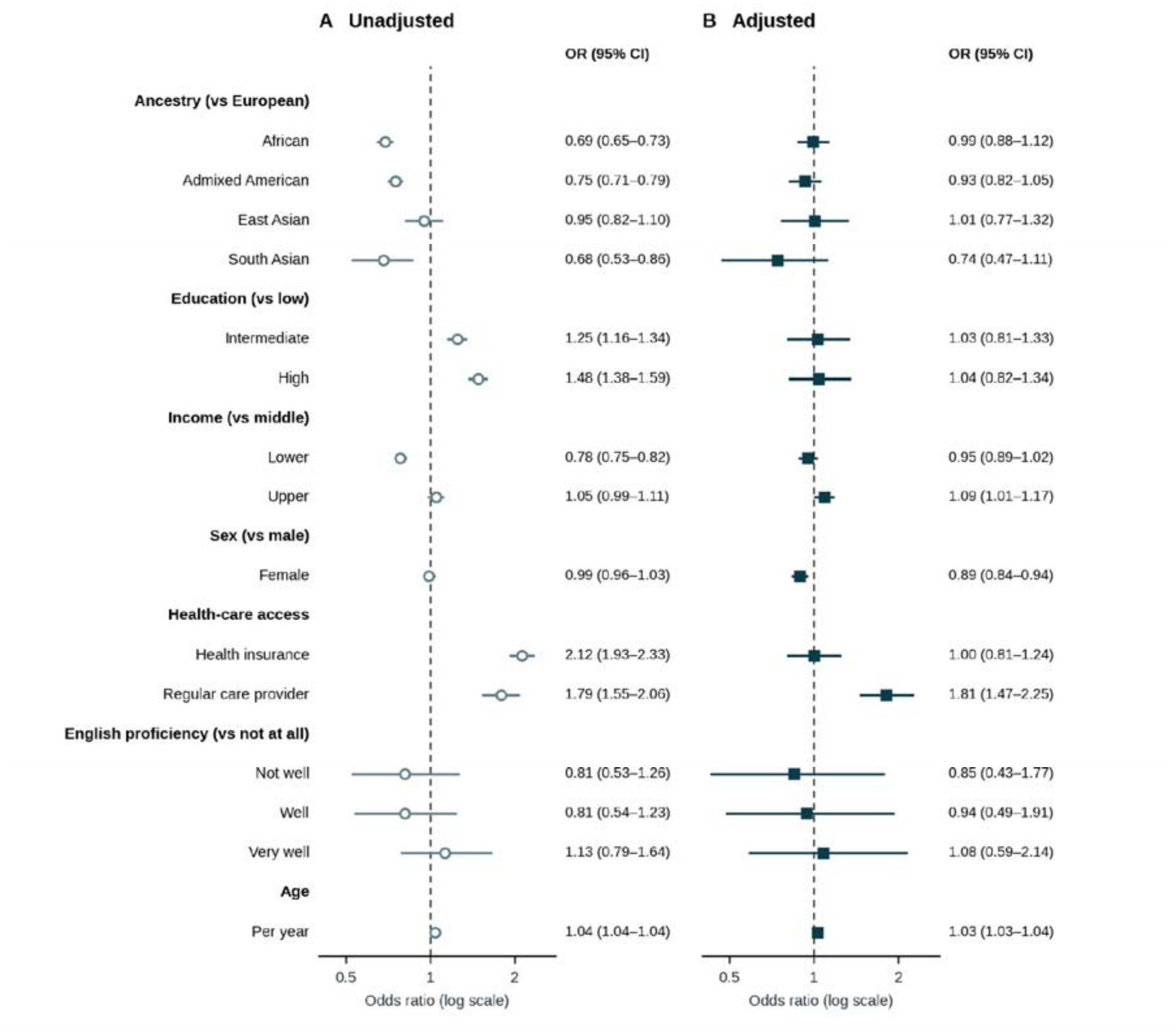
Unadjusted (A) and adjusted (B) odds ratios of screening in All of Us participants in the top 20% of the PRS distribution. Reference categories: European ancestry, low education, middle income, male sex and no English. The adjusted model included ancestry, age, sex, income, education, insurance, regular care provider and English proficiency. Horizontal lines are 95% confidence intervals; the dashed line marks OR = 1.

